# Cost-Utility and Budget Impact of Kidney Replacement Therapies for End-Stage Kidney Disease in Nigeria: An analysis from the perspective of the National Health Insurance Authority

**DOI:** 10.64898/2026.12.30.26369925

**Authors:** Bello Usman Ardo, Patricia Nyokabi, Abdulrasheed Hassan Yusuf, Usman Gwarzo, Chukwuemeka Nebe, Muhammad Bashar Jibril, Lumbwe Chola, Kelechi Ohiri, Yakubu Adole Agada-Amade

## Abstract

**Background:** Chronic kidney disease affects 20 - 30 million Nigerians, with end-stage kidney disease (ESKD) leading to >80 - 90% mortality when untreated. Kidney replacement therapy (KRT) access remains severely limited, dominated by haemodialysis (HD) in urban centres, while peritoneal dialysis (PD) and kidney transplantation (KT) are marginal. The National Health Insurance Authority (NHIA) reimburses only limited HD sessions, resulting in high treatment abandonment and catastrophic expenditure.

**Objectives:** This study evaluates the cost-utility and 5-year budget impact of HD, PD, and KT expansions to inform sustainable NHIA reimbursement policies in Nigeria.

**Methods:** A Markov state-transition model (5 states: untreated ESKD, HD, PD, KT, death; 10-year horizon; 6-month cycles; 3% discounting; NHIA payer perspective) compared five scenarios: status quo and annual 2% coverage increases in HD, PD, KT, or all modalities combined. Outcomes included costs (2024 USD), quality-adjusted life years (QALYs), incremental cost-effectiveness ratios (ICERs; threshold $4,140/QALY), and probabilistic/budget impact analyses (2026-2030; 8% base ESKD growth).

**Results:** All expansions improved QALYs versus status quo (2.34 QALYs). KT-focused expansion yielded 3.98 QALYs (ICER $13,274/QALY) and mixed expansion 4.69 QALYs (ICER $33,710/QALY from KT). HD- and PD-only strategies were extendedly dominated. None met the conservative WHO threshold, but KT showed highest cost-effectiveness probability at intermediate willingness-to-pay levels. Five-year NHIA budget impact: status quo $46.5 million; KT +$19.5 million; mixed +$34.7 million. KT remained most fiscally resilient across growth sensitivities.

**Conclusions:** KT prioritisation offers the best value-for-money and fiscal stability for NHIA reimbursement, with complementary PD for rural access. Phased implementation, procurement reforms, deceased donation legislation, and monitoring are essential to reduce ESKD mortality, promote equity, and advance universal health coverage in Nigeria.

## Introduction

Chronic kidney disease (CKD) is a global emergency affecting an estimated 850 million people worldwide, with nearly 80% residing in low- and middle-income countries (LMICs) [1]. In LMICs, the etiology of CKD is heterogeneous, driven by hypertension, diabetes, chronic glomerulonephritis (often 30–60% of cases), infections (e.g., HIV, hepatitis, schistosomiasis), and environmental exposures including herbal medicines, heavy metals, and contaminated water [2-4]. Late diagnosis is common, leading to rapid progression to end-stage kidney disease (ESKD) and high mortality. Access to care is severely limited, with only 0.6 nephrologists per 100,000 CKD patients compared to over 25 in high-income countries [5]. Sub-Saharan Africa (SSA) bears a particularly acute burden, with prevalence estimates of 12.2 - 16.5% overall and up to 21.3% in western Africa; untreated ESKD mortality exceeds 80 - 90% due to minimal kidney replacement therapy (KRT) coverage [2, 6].

In Nigeria, CKD prevalence ranges from 10 - 19% among adults, affecting approximately 20 - 30 million individuals, with higher rates in urban areas and among those with hypertension (17 - 36% of cases) or diabetes [7, 8]. The disease disproportionately affects young and middle-aged males, with mean age at presentation approximately 40 years; awareness of CKD remains low, resulting in late presentation at ESKD stages [7]. Treatment of CKD is affected by limited infrastructure and expertise. Only 186 dialysis centres exist, predominantly in urban hubs like Lagos and Abuja, serving fewer than 5,000 patients regularly despite an estimated annual need exceeding 1 million [9]. This treatment gap is compounded by a nephrologist-to-patient ratio of approximately 1:1 million and heavy reliance on out-of-pocket payments.

KRT for ESKD in Nigeria and other LMICs primarily comprises haemodialysis (HD), peritoneal dialysis (PD), and kidney transplantation (KT). HD dominates (90% of provided KRT) due to relative infrastructure availability but is constrained by high costs, electricity dependency, infections, and vascular access issues [10, 11]. PD offers home-based flexibility and potential rural access but is limited (<5% of cases) by supply chain barriers, peritonitis risks, and lack of training [12]. KT provides the best long-term outcomes and cost-effectiveness after the first year but remains rare (<10 procedures per million population) owing to donor shortages, ethical concerns, and limited surgical capacity [10, 13].

The Nigerian National Health Insurance Authority (NHIA) currently reimburses only the first six HD sessions in select facilities, after which patients face prohibitive ongoing costs, leading to high rates of treatment abandonment and death within months [14]. Nigeria’s health system faces intense resource competition, and decisions on high-cost interventions like KRT have historically relied on clinical evidence alone, with limited systematic economic evaluation [14, 15]. No comprehensive Nigeria-specific health technology assessment (HTA) has previously compared the long-term costs, outcomes, and budget impact of HD, PD, and KT.

This HTA, commissioned by the NHIA, addresses this evidence gap. The overarching aim is to evaluate the clinical and economic impact of HD, PD, and KT for adult ESKD patients in Nigeria, informing evidence-based decisions on sustainable reimbursement and coverage under the national health insurance benefits package. Specific objectives are: (1) to synthesise global and regional evidence on KRT effectiveness and cost-effectiveness, contextualised for Nigeria; (2) to conduct a cost-utility analysis using Markov modelling; (3) to estimate the 5-year budget impact of alternative coverage scenarios; and (4) to provide policy-relevant recommendations for equitable, sustainable KRT integration.

## Methods

### Study design and perspective

This economic evaluation employed a cost-utility analysis (CUA) alongside a budget impact analysis (BIA) to evaluate kidney replacement therapy (KRT) modalities for adults with end-stage kidney disease (ESKD) in Nigeria. The analysis adopted the National Health Insurance Authority (NHIA) payer perspective, focusing on direct medical costs reimbursable under the national health insurance benefits package. Indirect costs, out-of-pocket expenditures, and non-medical costs were excluded. The evaluation followed the Consolidated Health Economic Evaluation Reporting Standards 2022 (CHEERS 2022) guidelines [16].

### Model structure

A state-transition Markov model was constructed in Microsoft Excel by adapting a published economic model previously developed to evaluate ESKD in Kenya [17], and tailoring its parameters and structure to the Nigerian context. The model (Figure 1) comprised five mutually exclusive health states: (1) ESKD without KRT (untreated), (2) haemodialysis (HD), (3) peritoneal dialysis (PD), (4) kidney transplantation (KT), and (5) death. Transitions occurred in 6-month cycles over a 10-year time horizon, with half-cycle correction applied. A lifetime horizon was explored in sensitivity analyses.

**Fig 1.**
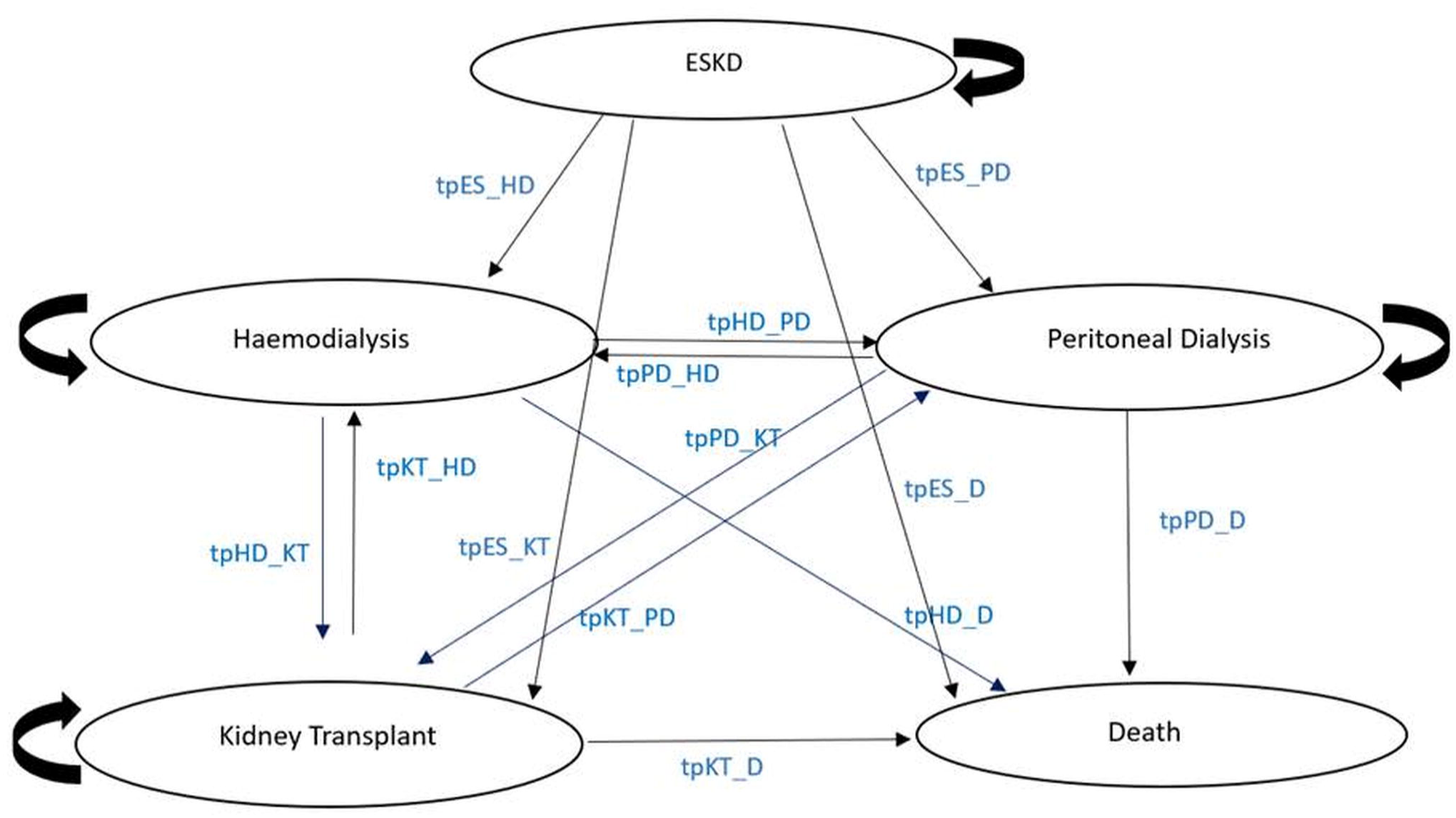
Model structure.

Patients entered the model in the ESKD without KRT state or, for incident cases, transitioned directly to a KRT modality based on coverage scenarios. From any KRT state, patients could remain on the same modality, switch modalities (e.g., HD to PD or KT), experience graft failure (returning to dialysis), or die. Death could occur from any state due to background mortality, modality-specific complications, or cardiovascular events.

### Model assumptions

The model was built on several key structural and analytical assumptions. Patients enter the model upon diagnosis of end-stage kidney disease (ESKD) and either transition to kidney replacement therapy, haemodialysis, peritoneal dialysis, or kidney transplantation; or remain in untreated ESKD in the subsequent cycle depending on access, affordability, and clinical eligibility. All transitions are governed by cycle-specific transition probabilities applied over a 10-year time horizon using 6-month cycles, and these probabilities remain constant over time unless varied in scenario analyses. Death is treated as an absorbing health state with no subsequent transitions. Health-related utility values are assumed to remain constant within each health state without varying by time since entry. Both costs and health outcomes are discounted at 3% per annum, aligning with WHO-CHOICE recommendations and proposed Nigerian Health Technology Assessment reference case guidelines. Finally, because the analysis focuses on adult chronic ESKD and local data are limited, paediatric patients, acute kidney injury, and re-transplantation are not explicitly modelled.

### Model input parameters and sources

Model inputs were derived from a systematic review of economic evaluations of kidney replacement therapy [15], supplemented by a targeted literature review of studies published between 2016 and 2025 to capture more recent evidence. Full search details for the supplementary review are provided in the Supplementary material. Where available, Nigeria-specific data were prioritized to parameterize the model. Transition probabilities covering modality-specific survival, graft failure, and peritonitis rates, were sourced from international registries and LMIC-adapted meta-analyses, with adjustments made for the Nigerian context to reflect higher infection risks and treatment dropout rates. Direct medical costs, expressed in 2024 US dollars, encompassed items reimbursable by the National Health Insurance Authority (NHIA), including dialysis sessions and consumables, transplant surgery, immunosuppressive therapy, routine monitoring, and management of complications; Nigerian unit costs were applied wherever available, such as subsidised haemodialysis at approximately $7-8 per session in federal facilities. Health-related quality-of-life weights (utilities) were obtained from published EQ-5D-based estimates and adapted to the Nigerian setting to account for lower utilities associated with untreated ESKD and dialysis due to access barriers. Consistent with WHO-CHOICE recommendations, an annual discount rate of 3% was applied to both costs and health outcomes, and all input parameters, sensitivity ranges. All input parameters, ranges for sensitivity analysis, and sources are detailed in Table 1.

**Table 1.** Parameters used in the economic model of KRT strategies in Nigeria.

| **PARAMETER** |  | **SOURCE** |
|---|---|---|
| **Transitional Probabilities (TP)** |  |  |
| ES→ES | 0.7587 | Okoye et al., 2022; Arogundade et al., 2011 |
| ES → HD | 0.0200 | Okoye et al., 2022; Arogundade et al., 2011 |
| ES → PD | 0.0003 | Okoye et al., 2022; Arogundade et al., 2011 |
| ES→ KT | 0.0002 | Okoye et al., 2022; Arogundade et al., 2011 |
| ES → D | 0.2208 | Mortality statistics SA, 2016, 17,18 |
| HD→ HD | 0.7950 | Moradpour et al., 2020 |
| HD→ PD | 0.0665 | Moradpour et al., 2020 |
| HD→ KT | 0.0035 | Moradpour et al., 2020 |
| HD→ D | 0.1350 | Moradpour et al., 2020 |
| PD →PD | 0.7600 | Moradpour et al., 2020 |
| PD → HD | 0.0400 | Moradpour et al., 2020 |
| PD → KT | 0.0750 | Moradpour et al., 2020 |
| PD → D | 0.1250 | Moradpour et al., 2020 |
| KT →PD | 0.9450 | Moradpour et al., 2020 |
| KT → HD | 0.0030 | Moradpour et al., 2020 |
| KT→ KT | 0.0350 | Moradpour et al., 2020 |
| KT → D | 0.0170 | Moradpour et al., 2020 |
| **Cost Parameters (in USD)** |  |  |
| Conservative care of ES | 1,898.99 | Agada-Amade et al., 2024 |
| Direct medical cost of HD 1<sup>st</sup> year | 19,040.32 | Lang et al., 2022 |
| Direct medical cost of HD 2<sup>nd</sup> year | 18,338.32 | Lang et al., 2022 |
| Direct medical cost of PD 1<sup>st</sup> year | 16,336.59 | Ratios adopted from Obiagwu et al., 2014 |
| Direct medical cost of PD 2<sup>nd</sup> year | 15,734.28 | Ratios adopted from Obiagwu et al., 2014 |
| Direct medical cost of KT 1<sup>st</sup> year | 37,271.00 | Lang et al., 2022 |
| Direct medical cost of KT 2<sup>nd</sup> year | 6,709.30 | Lang et al., 2022 |
| **Utility Parameters** |  |  |
| ES state | 0.53 | Expert opinion |
| HD state | 0.60 | Yang F, Liao M, Wang P, et al., 2021 |
| PD state | 0.66 | Yang F, Liao M, Wang P, et al., 2021 |
| KT state | 0.73 | Yang F, Liao M, Wang P, et al., 2021 |

### Outcomes

Primary outcomes were lifetime costs (USD), life years (LYs), quality-adjusted life years (QALYs), and incremental cost-effectiveness ratios (ICERs; USD per QALY gained). The willingness-to-pay (WTP) threshold was set at 3 × Nigeria’s 2024 GDP per capita (∼$4,140/QALY) per WHO-CHOICE guidance.

### Sensitivity analysis

To account for parameter uncertainty, both one-way and probabilistic sensitivity analyses (PSA) were performed. One way sensitivity analysis varied each key parameter individually across plausible ranges (e.g., ±20–50% for probabilities and costs; 0% and 6% for discount rates) while holding all others constant. Results are presented in a tornado diagram showing the impact on the ICER. PSA used 1,000 Monte Carlo simulations, simultaneously sampling all parameters from appropriate distributions (beta for probabilities/utilities, gamma for costs). Results are displayed as a cost-effectiveness scatterplot and cost-effectiveness acceptability curve (CEAC) across a range of willingness-to-pay (WTP) thresholds.

### Deciding the cost-effective options

To identify the most cost-effective kidney replacement therapy strategy for the National Health Insurance Authority (NHIA), we conducted a multi-step incremental analysis following standard health economic decision rules. First, all coverage scenarios were ordered in a league table from lowest to highest total effectiveness, measured in quality-adjusted life years (QALYs), so that additional costs could be evaluated sequentially against additional health gains.

Next, we screened out inefficient options using two dominance criteria. Under strong dominance, a scenario was eliminated if it cost more while delivering fewer QALYs than a competing option. Under extended dominance, a scenario was excluded if its incremental cost-effectiveness ratio (ICER) exceeded that of a more effective strategy, which shows that a combination of alternative strategies could achieve greater health benefits for the same or lower cost.

The scenarios that remained after removing dominated options formed the cost-effectiveness frontier. Along this frontier, incremental cost-effectiveness ratios were recalculated stepwise by comparing each efficient strategy only against the next more effective, non-dominated alternative. Finally, we assessed these frontier ICERs against a willingness-to-pay threshold set at three times Nigeria’s 2024 gross domestic product per capita (approximately $4,140 per QALY) in line with WHO-CHOICE guidance. The preferred option was defined as the strategy yielding the highest QALYs below this threshold, or, when all strategies exceeded the benchmark, the frontier option with the lowest ICER relative to the status quo as the most practical value-for-money choice.

### Budget Impact Analysis

A budget impact analysis (BIA) was conducted from the perspective of the National Health Insurance Authority (NHIA) to estimate the incremental financial consequences of implementing each kidney replacement therapy (KRT) coverage expansion scenario over a 5-year horizon (2026 to 2030) compared with the status quo. This near-term timeframe was selected to align with routine NHIA fiscal planning cycles.

In the base-case model, the prevalent treated end-stage kidney disease (ESKD) population starts at approximately 5,000 patients in 2026. This conservative starting figure reflects the midpoint of reported national estimates (4,000 to 6,000 patients) receiving chronic KRT, primarily haemodialysis, across roughly 186 dialysis centres in Nigeria [9, 18, 19]. Alongside this treated group, an additional prevalent pool of 50,000 to 100,000 untreated ESKD cases was assumed, from which newly treated patients enter the model each year. Because NHIA coverage currently spans roughly 10% of the Nigerian population, we assumed that 10% of the total ESKD population would be reimbursed under the authority, establishing an initial NHIA cohort of 500 patients. Over the 5-year horizon, the total treated and untreated ESKD population was projected to grow at 8% annually to capture incident disease, improved diagnosis, and survival trends.

Consistent with the cost-utility scenarios, each active expansion strategy assumes a 2% annual increase in the proportion of eligible patients receiving the targeted modality or modalities, accompanied by a corresponding reduction in the untreated ESKD state. Only direct medical costs reimbursable by the NHIA, such as dialysis sessions, transplant surgery, immunosuppressive therapy, and routine monitoring, were included, while indirect costs, out-of-pocket expenditures, and non-medical costs were excluded. In keeping with short-term BIA conventions, costs were not adjusted for price inflation beyond the 3% annual discount rate applied in the base-case model.

The incremental budget impact was calculated as the difference in total NHIA expenditure between each expansion scenario and the status quo over the 5-year period, with annual breakdowns, cumulative totals, and incremental figures reported in millions of US dollars. To examine how variations in disease incidence would affect fiscal requirements, sensitivity analyses tested alternative annual ESKD population growth rates of 5% and 12%

## Results

### Base-case Cost-Utility Analysis

Over the 10-year time horizon, the status quo scenario (SCE 1) yielded 2.34 quality-adjusted life years (QALYs) per patient at a total cost of $15,783 (2024 US dollars) from the National Health Insurance Authority (NHIA) perspective (Table 2). All expansion scenarios improved health outcomes relative to the status quo, with incremental gains ranging from 0.18 QALYs under the haemodialysis-focused strategy (SCE 2) to 2.35 QALYs under the mixed-modality strategy (SCE 5). While higher spending consistently produced greater health gains, the balance between cost and benefit differed markedly across modalities.

**Table 2.**
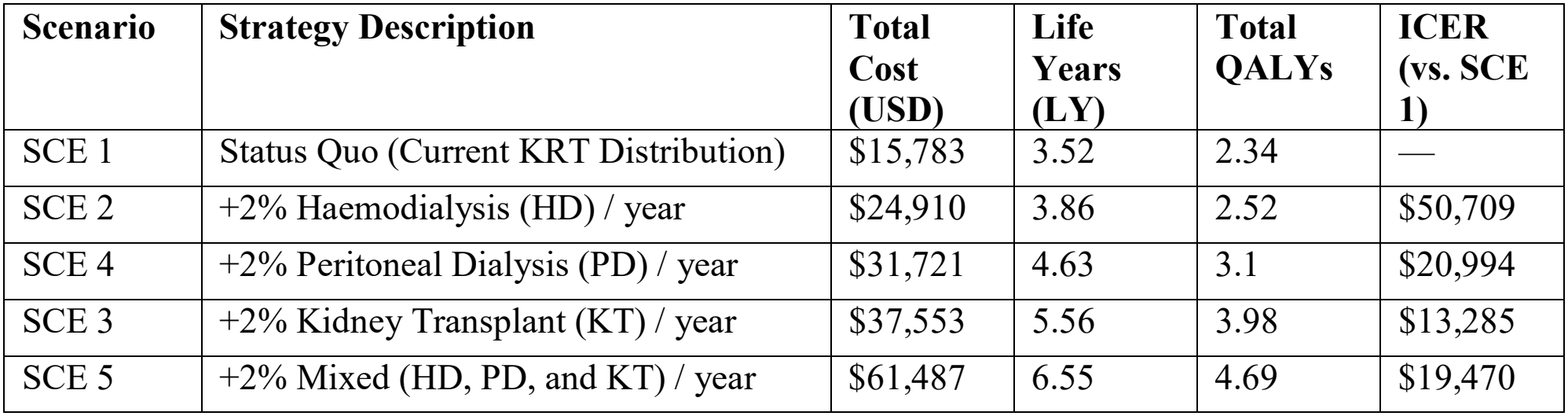
Summary of total costs, LYs, and QALYs for all scenarios.

The status quo remained the least costly option for the NHIA but resulted in the lowest survival and quality of life. Expanding haemodialysis alone (SCE 2) offered only modest health improvements at a high incremental cost-effectiveness ratio of $50,709 per QALY, largely reflecting the recurring costs of dialysis consumables and frequent hospital visits in Nigeria. By contrast, shifting toward a kidney transplantation-focused strategy (SCE 3) produced a marked improvement in health outcomes, adding nearly 1.64 QALYs compared with the status quo. Its incremental cost-effectiveness ratio against the baseline ($13,285 per QALY) was more favourable than those of either single-modality dialysis expansion, pointing to stronger value for money. Meanwhile, the mixed-modality approach (SCE 5) delivered the largest total health gain at 4.69 QALYs, though at the highest total cost ($61,487), reflecting simultaneous expansion across all three replacement therapies to lower overall mortality.

### Analysis of dominance and the cost-effectiveness frontier

While both Scenario 2 (+2% HD) and Scenario 4 (+2% PD) improved health outcomes over the baseline, they were subject to extended dominance. Scenario 3 (KT) provided significantly higher health gains (3.98 QALYs) at a much lower cost-per-QALY ($13,285) than either dialysis expansion. Mathematically, this means that choosing HD or PD expansion alone would be an inefficient use of the NHIA budget because the investment price for health is cheaper when investing in transplantation. The two strategies (HD and PD) were then removed from the analysis. No strong (simple) dominance was observed (i.e., no scenario was both more costly and less effective than another). After ruling out dominated strategies, the remaining options (SCE 1, SCE 3, SCE 5) form the Efficient Frontier (Table 3). This frontier represents the menu of optimal choices for the NHIA, where each step up in health comes at the lowest possible additional cost. ICERs were recalculated stepwise, comparing each scenario only to the next most effective non-dominated alternative: from SCE 1 to SCE 3: $13,274 per additional QALY; and from SCE 3 to SCE 5: $33,710 per additional QALY

**Table 3.** KRT scenarios in the efficient frontier.

| **Strategy** | **Total Cost** | **Total QALYs** | **Incremental Cost** | **Incremental QALYs** | **ICER (\$/QALY)** |
|---|---|---|---|---|---|
| SCE 1 | \$15,783 | 2.34 | — | — | — |
| SCE 3 | \$37,553 | 3.98 | \$21,770 | 1.64 | \$13,274 |
| SCE 5 | \$61,487 | 4.69 | \$23,934 | 0.71 | \$33,710 |

These ICERs represent the incremental price of moving from one efficient policy to the next. Scenario 3 (transplant-focused) offers the most favourable single-modality shift, while SCE 5 represents the maximum attainable health gain if budget allows. Moving from SCE 3 to SCE 5 helps to gain the absolute maximum health benefit by expanding all modalities, the cost increases to $33,710 for each additional QALY gained over the transplant-only strategy.

### Uncertainty Analysis

One-way sensitivity analysis showed that results were most sensitive to the discount rate for outcomes, KT utility values, and discount rate for costs (Figure 2). Higher discount rates reduced the relative advantage of KT by undervaluing long-term QALY gains.

**Fig 2.**
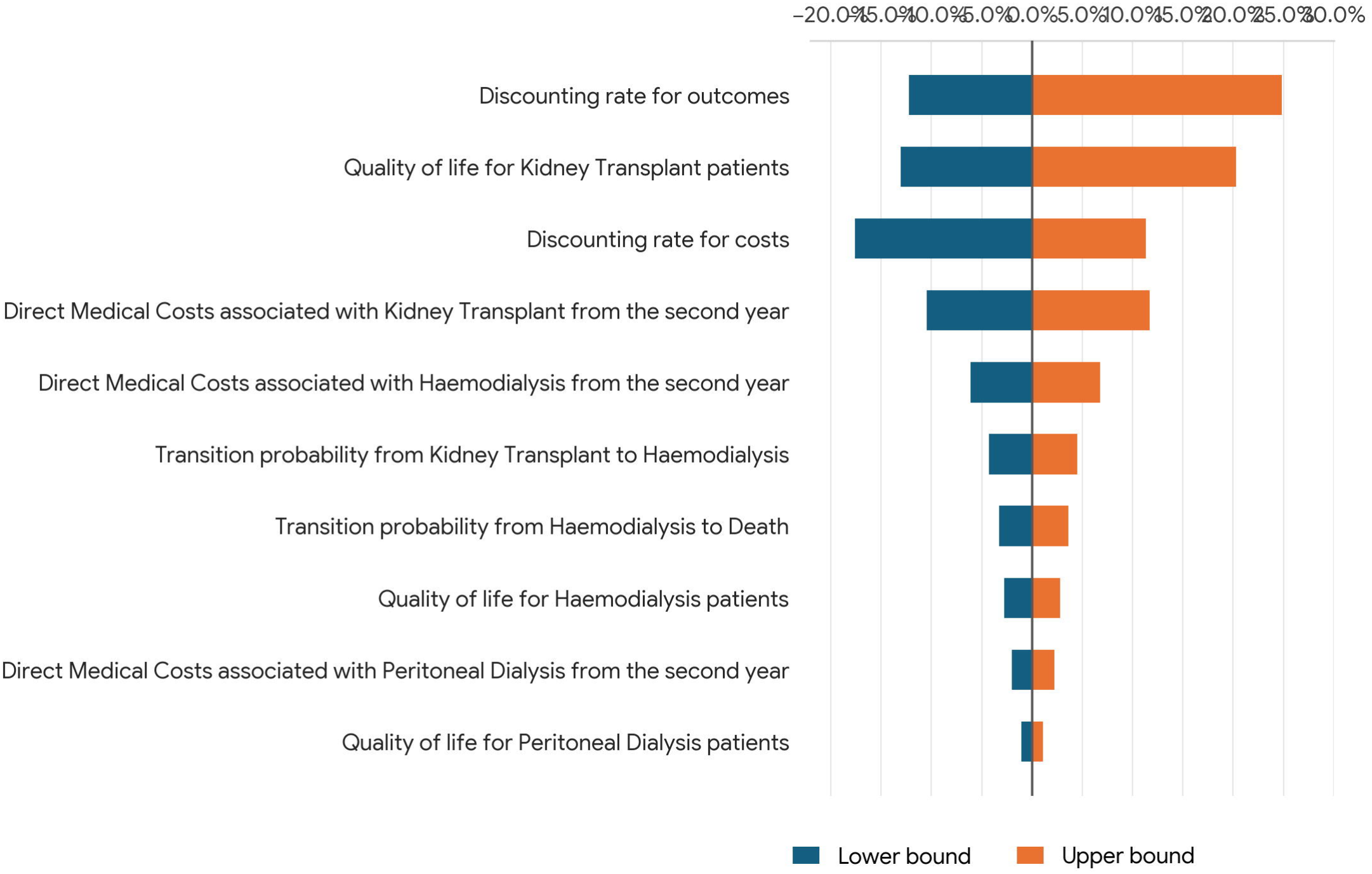
One-way sensitivity analysis.

Probabilistic sensitivity analysis (1,000 Monte Carlo simulations) placed most iterations in the north-east quadrant of the cost-effectiveness plane, confirming that all expansions were more effective but more costly than status quo (Figure 3). The SCE 3 cloud was positioned furthest right and lowest among single-modality options, indicating superior efficiency. SCE 5 iterations showed the greatest spread, reflecting higher uncertainty in mixed expansion.

**Fig 3.**
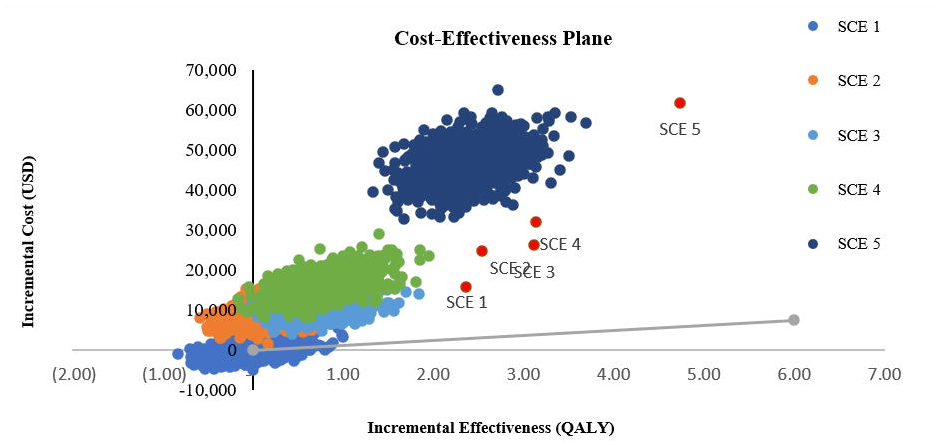
Cost-Effectiveness Plane of KRT Scenarios for ESKD in Nigeria.

The cost-effectiveness acceptability curve (CEAC; Figure 4, to be inserted) demonstrated that at the WHO threshold ($4,140/QALY), status quo had the highest probability of being optimal. However, SCE 3 showed the steepest increase in probability above ∼$10,000–$20,000/QALY, making it the most likely cost-effective strategy at intermediate willingness-to-pay levels realistic for NHIA prioritisation.

**Fig 4.**
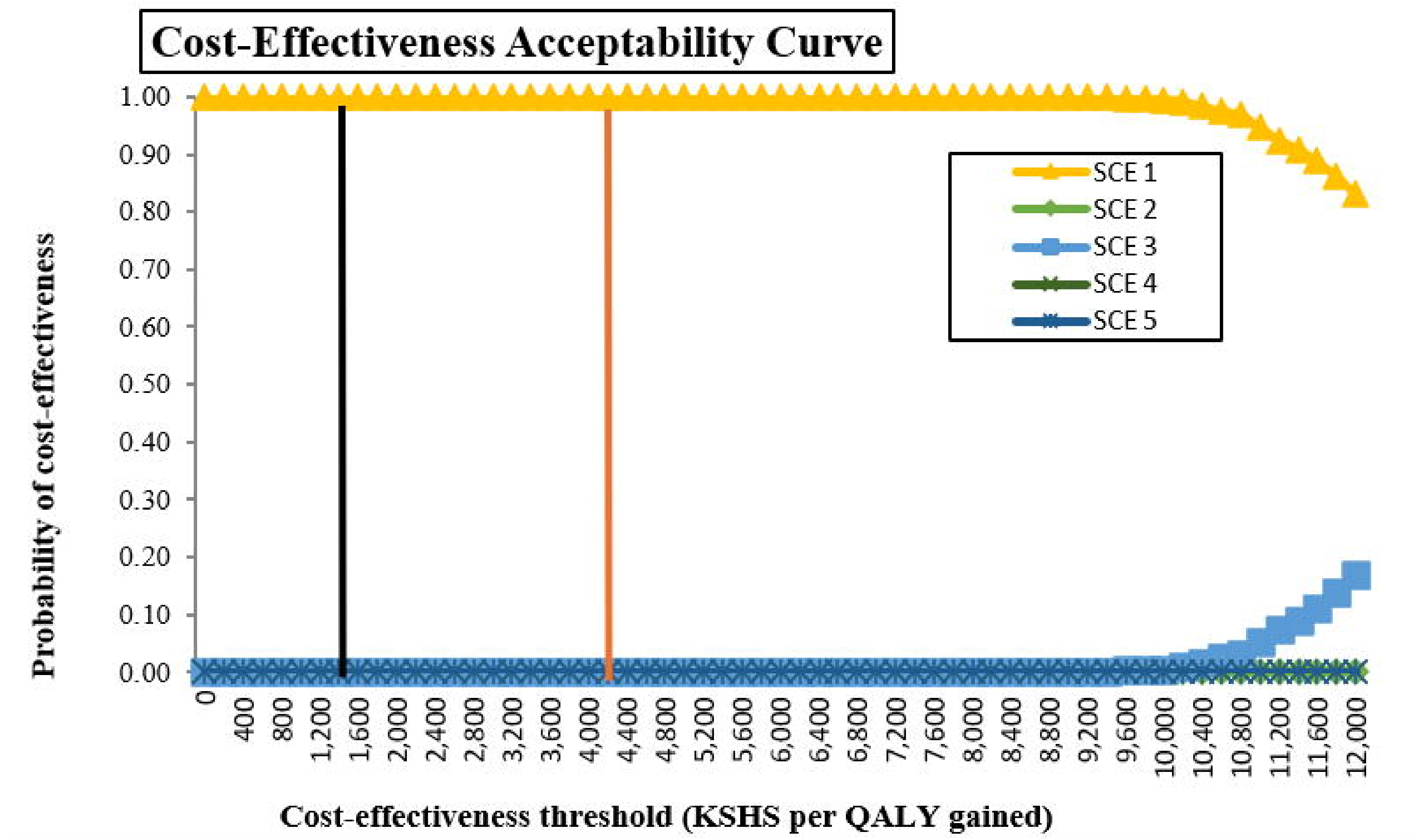
CEAC showing the probability of each KRT scenario being optimal across varying willingness-to-pay thresholds.

### Budget impact analysis

Over the 5-year horizon (2026–2030), assuming 8% annual ESKD growth, status quo required cumulative NHIA expenditure of $46.5 million to cover an estimated treated population growing from approximately 500 reimbursed patients in 2026 to aout 700 by 2030. Incremental 5-year costs versus status quo were: a) SCE 2 (HD): +$9.1 million (total $55.6 million); b) SCE 4 (PD): +$15.5 million (total $62.0 million); c) SCE 3 (KT): +$19.5 million (total $66.0 million); d) SCE 5 (mixed): +$34.7 million (total $81.2 million). Table 5 provides the annual and cumulative breakdown.

**Table 4.** Five-year budget impact for NHIA (USD millions, 2026–2030)

| **Scenario** | **Year 1 (2026)** | **Year 2** | **Year 3** | **Year 4** | **Year 5** | **Total 5-Year Cost** | **Incremental vs. SCE 1** |
|---|---|---|---|---|---|---|---|
| SCE 1 | 7.9 | 8.6 | 9.2 | 10 | 10.8 | 46.5 | — |
| SCE 2 | 9.5 | 10.2 | 11.1 | 11.9 | 12.9 | 55.6 | 9.1 |
| SCE 3 | 11.3 | 12.2 | 13.1 | 14.2 | 15.3 | 66 | 19.5 |
| SCE 4 | 10.6 | 11.4 | 12.3 | 13.3 | 14.4 | 62 | 15.5 |
| SCE 5 | 13.8 | 14.9 | 16.1 | 17.4 | 18.8 | 81.2 | 34.7 |

Note: SCE=Scenario; NHIA=National Health Insurance Authority; USD=United States Dollars

**Table 5.** Five-year budget impact for NHIA for SCE 1, SCE 3 and SCE 5 (USD millions, 2026– 2030)

| Scenario | Growth Rate | Year 1 | Year 2 | Year 3 | Year 4 | Year 5 | Total 5-Year Cost | Incremental vs. Base (8%) |
|---|---|---|---|---|---|---|---|---|
| SCE 1 | Base (8%) | 7.9 | 8.6 | 9.2 | 10 | 10.8 | 46.5 | — |
|  | 5% ESKD growth | 7.9 | 8.3 | 8.7 | 9.2 | 9.6 | 43.8 | –2.7 |
|  | 12% ESKD growth | 7.9 | 8.9 | 9.9 | 11.1 | 12.5 | 50.3 | 3.8 |
| SCE 3 | Base (8%) | 11.3 | 12.2 | 13.1 | 14.2 | 15.3 | 66 | — |
|  | 5% ESKD growth | 11.3 | 11.8 | 12.4 | 13 | 13.7 | 62.2 | –3.8 |
|  | 12% ESKD growth | 11.3 | 12.6 | 14.1 | 15.8 | 17.7 | 71.5 | 5.5 |
| SCE 5 | Base (8%) | 13.8 | 14.9 | 16.1 | 17.4 | 18.8 | 81 | — |
|  | 5% ESKD growth | 13.8 | 14.5 | 15.3 | 16 | 16.8 | 76.4 | –4.6 |
|  | 12% ESKD growth | 13.8 | 15.5 | 17.4 | 19.4 | 21.8 | 87.9 | 6.9 |

Note: SCE=Scenario; ESKD=End Stage Kidney Disease; USD=United States Dollars

Fig 5 illustrates the growth in treated patients across scenarios. The status quo shows steady growth driven solely by ESKD incidence. Single-modality expansions (SCE 2/3/4) produce nearly identical patient trajectories due to the same 2% incremental coverage increase. Mixed expansion (SCE 5) exhibits the steepest rise, reflecting the combined effect of expanding all three modalities. These patient numbers directly drive the budget impact differences.

**Fig 5.**
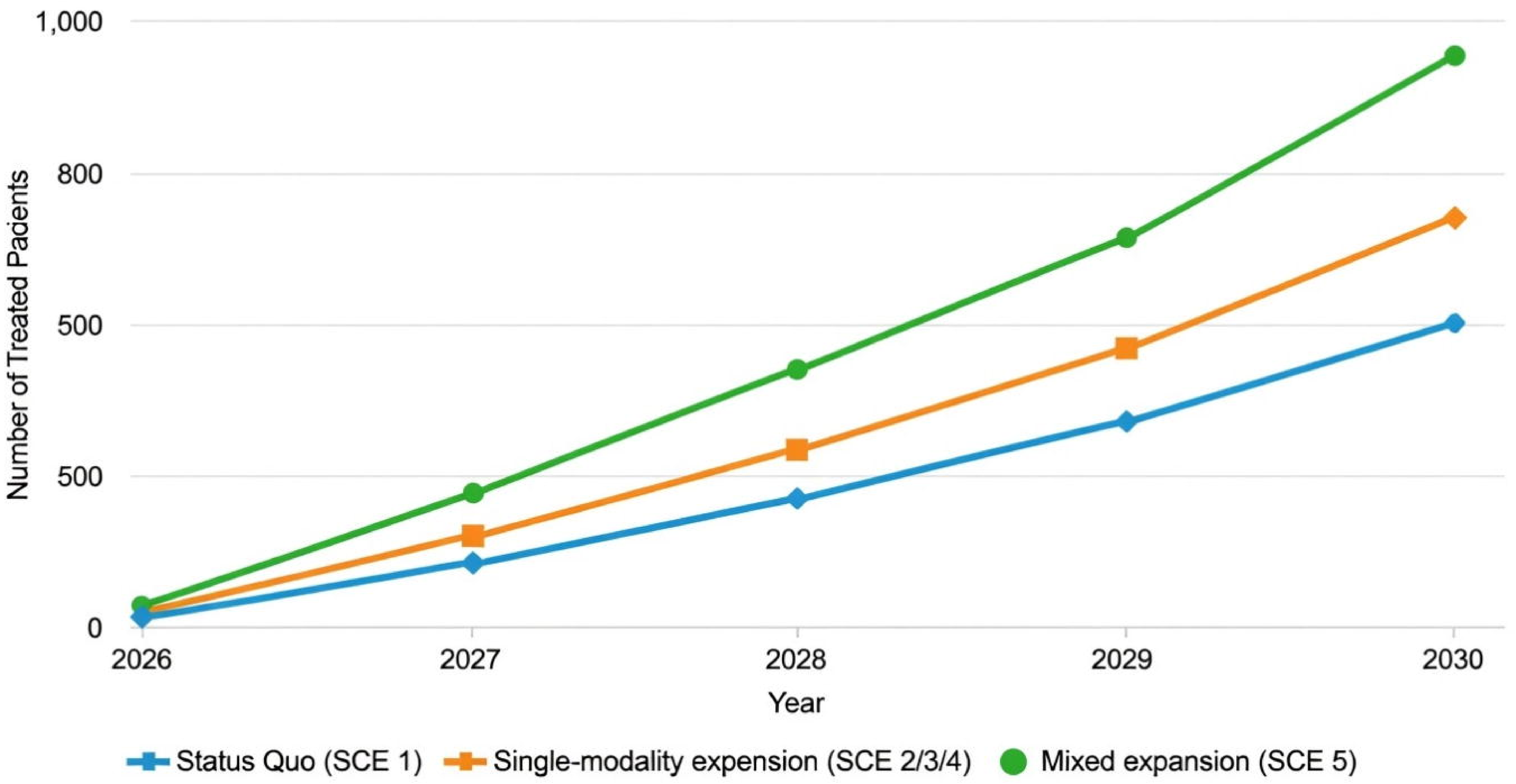
Total Treated Patients per Year by Scenario (2026–2030, 8% ESKD Growth)

The budget impact estimates highlight the substantial fiscal implications of scaling KRT access in Nigeria. While all active scenarios increase NHIA expenditure, KT prioritisation (SCE 3) offers the most balanced trade-off between cost and health gain, making it the most feasible single-policy shift in the near term. Mixed expansion (SCE 5) would require significantly greater fiscal space and is most vulnerable to higher ESKD incidence, underscoring the need for careful sequencing and resource mobilisation.

Sensitivity analysis on ESKD growth rates (5% and 12%) showed KT-focused expansion (SCE 3) as the most resilient: incremental costs varied by only ±$3.8 to $5.5 million across scenarios, compared to larger swings for SCE 5 (±$4.6 to $6.9 million). Table 6 details these results.

## Discussion

This study demonstrates that, among feasible NHIA reimbursement expansions for adult ESKD in Nigeria, a kidney transplantation-focused strategy (SCE 3) offers the strongest value-for-money, delivering the largest incremental QALY gain per additional dollar among single-modality options (ICER $13,274/QALY) and the most fiscally resilient 5-year budget impact. Mixed-modality expansion (SCE 5) maximises total health benefits but at substantially higher incremental cost ($33,710/QALY from SCE 3) and greater sensitivity to ESKD growth. HD- and PD-only expansions are extendedly dominated, confirming that continued heavy reliance on HD is inefficient in resource-constrained settings.

These results align with economic evaluations in LMICs, including a recent Markov modelling study of kidney replacement therapy in Kenya, where KT consistently emerges as the most cost-effective modality long-term, often dominating or offering ICERs below country-specific thresholds after the initial surgical phase [15, 17], and delivering strong health gains with low budgetary pressure. In comparable settings, including Kenya over shorter to intermediate horizons, KT break-even occurs within 2-4 years due to lower maintenance costs compared to recurring dialysis consumables and visits [15, 17]. The current HD-dominant model in Nigeria (∼90% of KRT) mirrors the "haemodialysis default" seen across SSA, driven by relative infrastructure feasibility but perpetuated by high recurrent costs, power outages, infections, and dropout rates of 50-70% [14, 20]. Our extended dominance of HD/PD expansions reinforces calls to shift reimbursement priorities toward higher-value modalities [11].

PD holds promise for rural equity and lower long-term resource intensity but faces persistent barriers in Nigeria: imported fluid costs, supply disruptions, peritonitis risks in low-hygiene environments, and limited training [12, 21]. While SCE 4 was dominated in the model, complementary PD-First policies (e.g., higher reimbursement, local production incentives) could enhance geographic access without competing directly with KT prioritisation.

The threshold gap (all ICERs exceed the conservative WHO-CHOICE benchmark ($4,140/QALY)), is typical for tertiary KRT in LMIC economies, where high upfront technology and drug costs contrast with limited fiscal space [15]. Yet inaction sustains devastating untreated ESKD mortality (>80-90%) and catastrophic household expenditure, undermining UHC goals. At intermediate WTP levels ($10,000 - $20,000/QALY) more realistic for NHIA decisions amid competing priorities, SCE 3 shows the highest probability of cost-effectiveness in PSA and CEAC analyses. KT prioritisation thus represents the most defensible near-term investment for reducing avoidable deaths and financial protection.

Budget impact results underscore fiscal trade-offs: KT expansion adds a moderate $19.5 million over 5 years (2026–2030, base 8% growth), with limited variation across sensitivity scenarios, while mixed expansion demands $34.7 million and is most vulnerable to faster ESKD incidence. These estimates are conservative, assuming only 10% NHIA coverage of the treated population and excluding indirect societal costs (e.g., lost productivity, transport), which would likely favour KT and PD further from a broader perspective.

Several limitations warrant consideration. First, reliance on global/LMIC-adapted inputs (transition probabilities, utilities) may not fully capture Nigeria-specific risks (e.g., higher infection rates, malnutrition impacts on graft survival). Local prospective data remain sparse, particularly for PD and KT outcomes. Second, the payer perspective excludes massive out-of-pocket burdens, potentially underestimating societal benefits of KT/PD. Third, the Markov structure simplifies real-world dynamics (e.g., no explicit paediatric subgroup, modality switching after year 1, or time-varying risks). The 2% annual increment is conservative and does not model accelerated growth post-reforms (e.g., deceased donation legislation). Finally, equity considerations (rural-urban, gender, socioeconomic) are implicit but not explicitly modelled; future analyses should incorporate distributional impacts.

Despite these constraints, the findings are robust across uncertainty analyses and consistent with LMIC evidence favouring KT and complementary PD over HD dominance. Policy implications for the NHIA are clear: prioritise full reimbursement for KT work-up, surgery, and first-year maintenance to capture long-term efficiencies; complement with targeted PD support for rural patients; reform procurement (bulk immunosuppression negotiation, local PD fluid production); and strengthen infrastructure (national organ registry, brain death law, decentralised training, primary-care CKD screening). A mandatory national kidney registry and periodic HTA updates will enable real-world monitoring and adaptive coverage.

In conclusion, strategic, phased expansion toward transplantation, supported by systemic reforms, offers Nigeria the most sustainable path to reduce ESKD mortality, promote equity, and advance UHC amid resource constraints. Immediate action is essential to avert preventable deaths from untreated kidney failure.

## Data Availability

All data produced in the present work are contained in the manuscript

## Author contributions

Bello Usman Ardo: Conceptualization, Formal analysis, Methodology, Writing – original draft, Writing – review & editing. Patricia Nyokabi: Conceptualization, Formal analysis, Methodology, Writing – review & editing. Abdulrasheed Hassan Yusuf: Conceptualization, Formal analysis, Methodology, Writing – review & editing. Usman Gwarzo: Writing – review & editing. Chukwuemeka Nebe: Writing – review & editing. Muhammad Bashar Jibril: Writing – review & editing. Lumbwe Chola: Conceptualization, Methodology, Supervision, Writing – review & editing. Kelechi Ohiri: Conceptualization, Methodology, Supervision, Writing – review & editing. Yakubu Adole Agada-Amade: Conceptualization, Methodology, Supervision, Writing – review & editing. All authors read and approved the final manuscript.

