## Supplementary Material for "Cost-Utility and Budget Impact of Kidney Replacement Therapies for End-Stage Kidney Disease in Nigeria: An analysis from the perspective of the National Health Insurance Authority"

**Supplementary File**

**LITERATURE REVIEW OF KIDNEY REPLACEMENT THERAPIES (KRTs)**

**IN END-STAGE KIDNEY DISEASE (ESKD)**

**Purpose and objective**

The review systematically identifies, synthesises, and extracts methodological characteristics and economic evaluation parameters, specifically model structures, health-state utility values, and cost inputs, from published cost-effectiveness and cost-utility analyses comparing kidney replacement therapies (haemodialysis, peritoneal dialysis, and kidney transplantation) for end-stage kidney disease between 2016 and 2025 to inform decision-analytic model parameterisation.

**Methods**

The study was conducted in accordance with the Preferred Reporting Items for Systematic Reviews and Meta-Analysis (PRISMA) 2020. The following online databases were systematically searched: Medline through PubMed, Embase and Scopus, over the last 10 years i.e., from 2016 to 22^nd^ November 2025.

The search terms are provided in the appendix and there were no restrictions on countries, regions or language. Studies were selected if they met the following criteria: included an empirical cost-effectiveness and/or costutility analysis (CEA, CUA) in adult or paediatric ESKD patients, considered comparison of any two kidney replacement therapies and reported any of the following outcomes: ICER, cost per quality-adjusted life year (QALY), cost per life year (LY) gained, incremental cost or incremental effectiveness. Studies were ineligible if they were partial economic evaluation studies, conference abstracts, poster presentation, commentaries, or review studies.

Four authors (BA, AY, LC and PN) independently selected studies by initially screening titles and abstracts. Full papers were then analyzed if a decision could not be made based on the abstract alone. Extracted data from full papers included study characteristics (i.e., study setting, economic evaluation type and design, willingness-to-pay (WTP) threshold, perspective, currency, discount rate, and time horizon), interventions and comparators, the study findings, including costs and utilities of interventions versus comparators, ICER, sensitivity analysis and study conclusions.

a) **Search Strategy**

| **Domain** | **Search Terms** |
| --- | --- |
| Patient/Population (P) | ‘end stage renal disease’ ‘end stage kidney disease’ |
| Intervention (I) | ‘kidney replacement therapy’ ‘peritoneal dialysis’ ‘hemodialysis’ ‘haemodialysis’ ‘kidney transplantation’ |
| Comparator (C) | *(as above)* |
| Outcome (O) | ‘quality adjusted life year’ ‘disability-adjusted life year’ ‘incremental cost effectiveness ratio’ ‘incremental cost’ ‘incremental effectiveness’ |
| Study Design (S) | ‘economic evaluation,’ ‘cost utility analysis,’ ‘cost effectiveness analysis’ ‘cost benefit analysis’ |

**b) Inclusion criteria**

Full economic evaluation studies

Published in the last 10 years (2016-2025)

Any 2 KRTs

Population- Adults

**c) Screening results**

i. **Medline through PubMed (search date 22^nd^ November 2025)**

| **Search number** | **Query** | **Results** |
| --- | --- | --- |
| 36 | #4 AND #15 AND #22 AND #27 (from 2016 - 2025) | 120 |
| 34 | #4 AND #15 AND #22 AND #27 from 2021 - 2025 | 68 |
| 30 | #4 AND #15 AND #27 | 823 |
| 29 | #4 AND #15 AND #22 | 555 |
| 27 | #23 OR #24 OR #25 OR #26 | 176,595 |
| 26 | 'economic evaluation' | 144,042 |
| 25 | 'cost effectiveness analysis' | 78,824 |
| 24 | 'cost utility analysis' | 111,623 |
| 23 | analyses, cost benefit[MeSH Terms] | 99,477 |
| 22 | #16 OR #17 OR #18 OR #19 OR #20 OR #21 | 73,990 |
| 21 | ICER | 8,161 |
| 20 | 'incremental cost effectiveness ratio' | 18,738 |
| 19 | 'incremental effectiveness' | 44,077 |
| 18 | 'incremental cost' | 25,237 |
| 17 | 'disability adjusted life year' | 10,457 |
| 16 | 'quality adjusted life year' | 32,469 |
| 15 | #5 OR #6 OR #7 OR #8 OR #9 OR #10 OR #11 OR #12 OR #13 OR #14 | 406,449 |
| 14 | 'kidney transplantation' | 162,118 |
| 13 | kidney transplantation[MeSH Terms] | 110,609 |
| 12 | hemodialysis | 192,191 |
| 11 | haemodialysis[MeSH Terms] | 133,227 |
| 10 | dialysis | 233,661 |
| 9 | 'peritoneal dialysis' | 39,023 |
| 8 | peritoneal dialysis[MeSH Terms] | 29,447 |
| 7 | 'kidney replacement therapies' | 261,797 |
| 6 | kidney replacement therapy[MeSH Terms] | 246,876 |
| 5 | kidney replacement therapies[MeSH Terms] | 246,876 |
| 4 | #1 OR #2 OR #3 | 153,309 |
| 3 | 'end stage kidney disease' | 153,309 |
| 2 | disease, end stage renal[MeSH Terms] | 105,511 |
| 1 | disease, end stage kidney[MeSH Terms] | 105,511 |

ii. **Scopus database (search date 22^nd^ November 2025)**

(( TITLE-ABS-KEY ( end stage renal disease ) ) OR ( TITLE-ABS-KEY ( end stage kidney disease ) )) AND (( TITLE-ABS-KEY ( kidney transplant ) ) OR ( TITLE-ABS-KEY ( haemodialysis ) ) OR ( TITLE-ABS-KEY ( hemodialysis ) ) OR ( TITLE-ABS-KEY ( peritoneal dialysis ) )) AND (( TITLE-ABS-KEY ( QUALITY adjusted life year ) ) OR ( TITLE-ABS-KEY ( incremental cost effectiveness ratio ) ) OR ( TITLE-ABS-KEY ( incremental effectiveness ) ) OR ( TITLE-ABS-KEY ( incremental cost ) ) OR ( TITLE-ABS-KEY ( disability adjusted life year ) )) AND (( TITLE-ABS-KEY ( cost benefit analysis ) ) OR ( TITLE-ABS-KEY ( cost utility analysis ) ) OR ( TITLE-ABS-KEY ( cost effectiveness analysis ) ) OR ( TITLE-ABS-KEY ( economic evaluation ) )) AND PUBYEAR > 2015 AND PUBYEAR < 2026

| **Period** | **Results** |
| --- | --- |
| 2021-2025 | 50 |
| 2016-2025 | **98** |

- **Embase database (search date 22^nd^ November 2025)**

| **DOMAIN** | **SEARCH TERM** | **RESULTS** |
| --- | --- | --- |
| Overall | 2016-2025 | **125** |
| Overall | 2021-2025 | 57 |
| S | 'cost effectiveness analysis‘/exp |  |
|  | 'cost utility analysis‘/exp |  |
|  | 'cost benefit analysis‘/exp |  |
|  | 'economic evaluation‘/exp |  |
| O | 'incremental cost effectiveness ratio‘/exp |  |
|  | 'disability-adjusted life year‘/exp |  |
|  | 'quality adjusted life year‘/exp |  |
| I | 'kidney transplantation‘/exp |  |
|  | 'peritoneal dialysis‘/exp |  |
|  | 'hemodialysis‘/exp |  |
|  | 'renal replacement therapy‘/exp |  |
| P | 'end stage kidney disease'/exp |  |

**PRISMA 2020 flow diagram for updated Systematic Reviews which includes searches of databases and registers.**

**Identification of new studies via databases and registers**

Records identified from:

Databases (N = 343)

- PubMed 120
- Scopus 98
- Embase 125

Records removed before screening:

Duplicate records removed.

(N =141)

**Identification**

Records excluded (N=168)

- 51 Not interested target population
- 66 not interested intervention
- 29 not interested outcome
- 22 not interested study design

Records screened (N = 202)

Reports assessed for eligibility

(N = 34)

**Screening**

Reports excluded (N=17)

- 9 conference, review, opinion, clinical guideline, poster
- 5 No full text
- 3 systematic review studies

New studies included in review

(N = 17)

**Included**

**Total studies included in review (N = 17)**

Figure 1:PRISMA Flow diagram

**Results**

**Study selection and characteristics**

There were 343 articles identified from the systematic search of online databases. Of these, 17 met the inclusion criteria after duplicates and ineligible studies were removed as shown in the PRISMA flow diagram.

Table 1 presents the general characteristics of the 17 studies included. Of these, 6, 10 and 1 were conducted in HIC, upper-MICs, and lower-MICs, respectively as per the World Bank classification, none were from low-income countries (LICs).

6 studies were from West-Pacific Region, 4 from South-East Asia, 2 each from European, East Mediterranean and North America then 1 was from the African region. Twelve studies included CUAs while five were both CUAs & CEAs.

Most studies (N=9) reported a societal public-provider perspective, 6 reported a health system (government) perspective while 4 reported a payer perspective. Three of the studies reported more than 1 perspective. While in 1 study the perspective was not stated.

The time horizon in the studies ranged from 5 years to lifetime, with 7 using a lifetime horizon. 3 had a 5-year time horizon, 6 had 10 years while 1 had 40 years. 2 studies had a cycle length of 1 month. All the rest had a cycle length of 1 year. All studies discounted for both health and outcomes, with the majority (N=13) applying a 3% discount rate, 2 reported a 3.5% discount rate while another 2 reported a 5% discount rate.

Table 1: Study Characteristics

|  | **Author (Year)** | **Country** | **Region** | **Country income level** | **Economic evaluation type** | **Perspective** | **Cycle length** | **Time horizon (years)** | **Discount rate (costs and outcomes)** |
| --- | --- | --- | --- | --- | --- | --- | --- | --- | --- |
| 1. | Assanatham et al. (2022) | Thailand | SEAR | UMIC | CUA | Societal & Government | 1 year | Lifetime | 3.0% |
| 2. | Assanatham et al. (2025) | Thailand | SEAR | UMIC | CUA | Societal | 1 year | Lifetime | 3.0% |
| 3. | Axelrod et al. (2018) | USA | AMR | HIC | CUA | Payer | 1 month | 10 years | 3.0% |
| 4. | Surendra et al. (2019) | Malaysia | WPR | UMIC | CUA | MOH | 1 year | 5 years | 3.0% |
| 5. | Erbe et al. (2023) | United Kingdom | EUR | HIC | CEA, CUA | Healthcare payer (NHS) and Societal perspective | 1 year | Lifetime horizon | 3.5% |
| 6. | Ferguson et al. (2020) | Canada | AMR | HIC | CUA | Health care payer | 1 month | 10 years | 5.0% |
| 7. | Gupta et al. (2022) | India | SEAR | LMIC | CEA, CUA | Societal | 1 year | Lifetime horizon | 3.0% |
| 8. | Hryshchuk et al. (2024) | Ukraine | EUR | UMIC | CUA |  | 1 year | 10 years | 3.0% |
| 9. | Afiatin et al. (2017) | Indonesia | WPR | UMIC | CUA | Societal, health provider | 1 year | Lifetime | 3.0% |
| 10. | Liu et al. (2020) | China | WPR | UMIC | CUA | Health system | 1 year | 10 years | 3.0% |
| 11. | Putri et al. (2022) | Indonesia | WPR | UMIC | CUA | Societal | 1 year | 40 years | 0.03 |
| 12. | Soni et al. (2025) | United Arab Emirates | EMR | HIC | CUA | Payer | 1 Year | 5 Years | 3.0% |
| 13. | Thaweethamcharoen et al. (2020) | Thailand | SEAR | UMIC | CUA | Societal | 1 year | Lifetime horizon | 3.0% |
| 14. | Thsehla et al. (2025) | South Africa | AFR | UMIC | CEA, CUA | Societal | 1 year | 5 years | 5.0% |
| 15. | Wong et al. (2020) | Hong Kong | WPR | HIC | CEA, CUA | Health provider | 1 year | Lifetime horizon | 3.0% |
| 16. | Yang et al. (2016) | Singapore | WPR | HIC | CEA, CUA | Societal perspective | 1 year | 10 years | 3.0% |
| 17. | Yousefi et al. (2024) | Iran | EMR | UMIC | CUA | Health system perspective | 1 year | 10 years | 3.5% |

All studies performed model-based analyses; two incorporated decision-analytic modelling , while all the rest had Markov modelling. The model states ranged from 3 to 12, with the majority (N=6) having 3 states. This is presented in Table 2.

Overall, the model states included: HD, PD, KT and Death. Some studies elaborated on the KRT modality states e.g., PD- CAPD, APD, CCPD; HD- Facility or In-center HD, Satellite HD, Home HD, Nocturnal or Short Daily HD (NSHD) at a Facility/Satellite, Nocturnal or Short Daily Home HD (NSHHD); KT- Alive with a functioning graft, Primary nonfunction.

Some studies incorporated KRT modality states with complications and those without e.g., HD with complications, HD with no complications. Lastly, one study included the duration since receiving the KT modality e.g., HHD (Years 1-5), HHD (Years 6+). This is shown in Table 2.

The costs and utilities were reported in accordance with the outlined model states.

Table 2: Model Parameters- Utilities and Costs

|  | **Author (Year)** | **Model Type** | **States** | **Utility values** | **Data source for utility values** | **Type and category of included cost** | **Currency and reference year of costs** | **Cost values** | **Data sources for cost values** |
| --- | --- | --- | --- | --- | --- | --- | --- | --- | --- |
| 1. | Assanatham et al. (2022) | Markov | 5- HD, CAPD, HD Chronic complications, PD Chronic complications, Death | HD 0.811, PD 0.731, HD with chronic complications 0.639, PD with chronic complications 0.599 | Patient interview | Direct medical, Direct non-medical & Indirect costs | US Dollars, 2021 | Annual costs.  HD 9079.12, PD 7955.20, HD with chronic complications 12120.91, PD with chronic complications 9220.85 | 15 hospital databases & Survey |
| 2. | Assanatham et al. (2025) | Markov | 5- HD, APD, CAPD, KT, Death | CAPD 0.89, APD 0.94, HD 0.811, KT 0.83 | Published literature | Direct medical, Direct non-medical & Indirect costs | Thai Baht, 2022 | Total lifetime cost APD 14,791,473 baht, CAPD 13,380,356 baht | Published literature |
| 3. | Axelrod et al. (2018) | Discrete event simulation model | 5- Alive with a functioning graft, primary nonfunction, maintenance dialysis, death with function, or death after graft failure while on dialysis | Only distributions given | Published literature | Direct medical costs | US Dollars, 2016 | ABOi LDKT $130,000, Compatible LDKT $94,000, Graft failure $94,508, Dialysis per month $3639 | Medicare claims data |
| 4. | Surendra et al. (2019) | Markov | 3- HD, CAPD, Death | HD 0.854, CAPD 0.905 | Primary data | Direct medical costs and staff emoluments, land, building | Malaysian Ringgit (RM), 2017 | Annual costs CAPD RM 37,576.03, HD RM 39,790.58 | Primary data |
| 5. | Erbe et al. (2023) | Markov | 12- PD, HHD (Years 1-5), HHD (Years 6+), ICHD (Years 1-5), ICHD (Years 6+), Death, Transplant, Post-transplant, HHD after transplant (Years 1-5), HHD after transplant (Years 6+), ICHD after transplant (Years 1-5), ICHD after transplant (Years 6+) | ICHD 0.56, HHD 0.58, PD 0.58, Transplant & post-transplant 0.81 | published literature | Direct medical, Direct non-medical & Indirect costs | British pounds, 2020 |  | NHS Best Practice Tariffs Database, other external databases and literature, Mean hourly earnings |
| 6. | Ferguson et al. (2020) | Markov | 6-HD (Facility HD/ Satellite HD), PD (CCPD/CAPD), HHD, Nocturnal or Short Daily Hemodialysis (NSHD) (Facility/Satellite), Nocturnal or Short Daily Home Hemodialysis (NSHHD), Transplant, Death | All dialysis 0.71, Transplant 0.82 | published literature | Direct medical costs | Canadian dollars, 2016 | Cost of facility-based HD (annual) $50,075.81, Cost of PD (annual) $39,289.38 (CCPD), $29,969.07 (CAPD), Cost of conventional HHD (annual) $23,824.69, Cost of intensive (nocturnal or short daily) facility-based HD (annual) $83,467.02, Cost of intensive (nocturnal or short daily) HHD (annual) $36,661.16, Cost of transplant procedure Living donor: $22,628.11, Deceased donor: $26,803.07, Cost of transplant workup Living donor: $2,667.03, Deceased donor: $3,282.58, Cost of transplant donor-related expenses Living donor: graft, $20,401.08; workup, $2,544.37; follow-up, $672.95, Deceased donor: graft, $41,624.78; workup, $235.19; follow-up, $0, Cost of transplant maintenance treatment (per 30-d cycle) Living donor: 0-90 d, $11,860.21; 91-360 d, $2,742.30; following years, $1,873.11 Deceased donor: 0-90 d, $10,578.09; 91-360 d, $3,238.82; following years, $2,084.95. | Ontario Renal Network and Published studies |
| 7. | Gupta et al. (2022) | Markov | 7- Kidney Failure (KF) patient, PD with no complication, PD with peritonitis, HD without complication, HD with complication, Death from natural sources, Death from KF | PD without complications 0.683, HD without complications 0.646 | Primary data, National wage rate | Direct medical, Direct non-medical & Indirect costs | Indian Rupee, 2019 |  |  |
| 8. | Hryshchuk et al. (2024) | Markov | 3- HD with no complications; HD with complications and Death. | HD with complications=0.55; HD without complications=0.61; patient with transplanted kidney=0.72: patient with kidney rejection (and on HD)=0.59 | Not stated | Direct medical and direct non-medical | US Dollars, 2023 | HD US $ 11351, KT (first year) US $ 28564, KT (second and subsequent years) US $ 5769 | Not stated |
| 9. | Afiatin et al. (2017) | Markov | 4- ESRD, HD, PD, Death | PD without complication= 0.82; HD without complication=0.70; PD with complication=0.31; HD with complication=0.37 | Indonesian EuroQoL EQ-5D-3L | Direct, Direct non-medical and indirect | Indonesian Rupiah, 2015 | Cost of supportive care 444,400, Cost of initial PD 13,724,975, Cost of initial HD 13,822,775, Annual maintenance cost for PD 88,926,820, Annual maintenance cost for HD 110,402,541, Annual cost of treating PD complications 8,207,800, Annual cost of treating HD complications 12,924,542 | Primary Data- Hospital billing and patient interviews |
| 10. | Liu et al. (2020) | Decision Tree & Markov model | 4- HD, PD, KT, and death | HD=0.76; PD=0.78; KT=0.77 | Literature | Direct medical costs | Chinese yuan, 2016 | Annual direct medical cost HD 70,712, PD 58,261.5, KT 1st year 210,983.6, 2nd year 11,038.0, 3rd year 64,530.9 | Published literature |
| 11. | Putri et al. (2022) | Markov | 3- CAPD, HD, and death | CAPD= 0.81 HD=0.65 | Direct patient interview | Direct, Direct non-medical and indirect | Indonesian Ruipah (IDR) with USD equivalents, 2020 | Pre-dialysis set-up CAPD 16,010,564, Pre-dialysis set-up HD 16,150,823, DMC_CAPD 142,328,780, DMC_HD 120,289,134, CAPD (complications) 9,592,093, HD (complications) 27,173,929, DNMC_CAPD 5,266,455, DNMC_HD 10,083,572, Indirect costs CAPD 7,196,578 HD 10,858,993 | Interview and hospital billing |
| 12. | Soni et al. (2025) | Markov | 3- KT, Dialysis, Death | HD= 0.55, Transplant= 0.72 | Average from Published Literature | Direct medical costs | AED (with USD in addition), 2025 | Pretransplant workup cost AED 45,000, Posttransplant cost in year 1,170,000, Posttransplant cost in year 2,120,000, Posttransplant cost in year 3,100,000, Posttransplant cost in year 4 80,000, Posttransplant cost in year 5 80,000 Cost for hemodialysis per annum per patient 276,000 | Data from private hospitals in the country |
| 13. | Thaweethamcharoen et al. (2020) | Markov model | 3 states- CAPD, APD, Death | CAPD 0.814, APD 0.786 | Literature |  | Thai baht, 2018 |  |  |
| 14. | Thsehla et al. (2025) | Markov model | 4 states- ESKD, HD, PD, Death |  | Literature |  | South Africa Rand, 2023 |  |  |
| 15. | Wong et al. (2020) | Markov model | 5 states- Home-based HD, Hospital-based HD, PD, Transplant and post-transplant, and Death. |  | previously published systematic review and previous HRQOL surveys |  |  |  |  |
| 16. | Yang et al. (2016) | Markov model | 3 Dialysis states (HD, CAPD, APD), KT and Death | 0.577 CAPD, 0.588 APD, 0.599 HD, 0.63 TX | Patient survey & A published meta-analysis |  | 2015 |  |  |
| 17. | Yousefi et al. (2024) | Markov model | 4 health states- HD, PD, KT, and death. | The mean (SD) utility values were 0.550 (0.468) for PD patients, 0.423 (0.549) for HD patients, and 0.695 (0.341) for kidney transplant patients | Patient interviews |  | 2022-2023 |  |  |
